# Methylphenidate Effects on Resting-State fMRI-EEG and Alcohol Craving in Comorbid Alcohol Use and Attention-Deficit/Hyperactivity Disorders: A Randomized Controlled Experiment

**DOI:** 10.64898/2026.12.11.26370265

**Authors:** Chia-Chuan Yu, Jacqueline Aloumanis, Laura Daniela Dueñas-Pincay, Ludmila De Faria, Sara Jo Nixon, Amanda Elton

## Abstract

Alcohol use disorder (AUD) frequently co-occurs with attention-deficit/hyperactivity disorder (ADHD). Methylphenidate (MPH) is a common stimulant treatment for ADHD but not often prescribed with comorbid AUD. Given the potential for MPH to normalize reward and cognitive processing, this study examined the effects of acute MPH on alcohol craving and its neural mechanisms in comorbid AUD/ADHD using resting-state fMRI-EEG. Thirty-three young adults with AUD and ADHD participated in a randomized, within-subjects, double-blinded, and placebo-controlled experiment. In two laboratory sessions, participants took a 20-mg oral dose of MPH (immediate release) or placebo in a counterbalanced manner approximately one hour before a resting-state fMRI-EEG scan. Alcohol craving was reported pre- and post-medication. Neural changes were examined with whole-brain functional connectivity (FC) of the bilateral ventral striatum (VS) and EEG alpha power. Compared with placebo, MPH was associated with significantly reduced craving (*p*=0.001), as well as decreased VS FC with frontal regions including the bilateral anterior cingulate cortex and superior medial frontal gyrus, and a parietal cluster covering the bilateral precuneus and posterior cingulate cortex. Furthermore, both frontal-striatal and parietal-striatal FC significantly mediated MPH effects on craving. However, EEG alpha power was not influenced by MPH in any region (*p*s>0.05). This proof-of-concept study demonstrated reduced craving in young adults with comorbid AUD/ADHD following an acute dose of MPH, which was explained by FC between regions involved in self-referential and reward processing, suggesting MPH-associated normalization of interactions between cognitive and reward systems may aid in decreasing alcohol craving.

## Introduction

Alcohol use disorder (AUD) — a preventable public health problem affecting nearly 1 in 5 U.S. adults [1] — is associated with poor health outcomes such as increased risk for cancers [2], suicide [3], and cognitive impairment [4]. AUD is characterized by excessive alcohol use, craving for alcohol, loss of control over drinking, interference with daily responsibilities, and withdrawal symptoms [5]. These negative correlates and consequences highlight the need to identify AUD treatments that target one or more of these symptoms.

Neuroimaging studies consistently link heavy drinking to disrupted reward-based decision making [6] and impaired cognitive control [7]. Effective communication across brain regions and networks is vital to support these cognitive processes. Resting-state functional magnetic resonance imaging has emerged as a useful tool to examine intrinsic brain activity in psychiatric populations [8]. FMRI-based resting-state functional connectivity (FC) is used to evaluate the synchrony between distinct brain regions-of-interest (ROIs) by calculating the correlations between their blood-oxygen-level-dependent (BOLD) signals. Previous studies reported aberrant FC of reward ROIs in AUD and binge drinking, particularly connectivity of the striatum [10–17]. Seed-based FC analyses by Arienzo et al. [10] demonstrated increased FC between right nucleus accumbens (NAcc) and bilateral orbitofrontal cortex (OFC), between left caudate and left OFC, and between left caudate and bilateral anterior cingulate cortex (ACC) among binge drinkers compared to light drinkers. These connections were positively correlated with binge drinking episodes, but only the NAcc-OFC connection positively correlated with alcohol craving [10]. Similarly, Kamarajan et al. [14] found subcortical-cortical hyperconnectivity between left NAcc and left posterior cingulate cortex (PCC) in AUD versus healthy controls. Given the importance of the striatum and frontal cortex to the reward circuit and goal-oriented processing in addiction [18,19], the altered FC may reflect maladaptive communication between regions involved in reward processing and top-down cognitive control, leading to difficulty in resisting alcohol use in AUD [12].

Resting-state oscillations measured with EEG also reflect intrinsic brain activity relevant to AUD. Oscillations of different frequency bands (e.g., theta [4-8 Hz] and alpha [8-12 Hz]) correspond to different cognitive states, while oscillations at different locations are derived from distinct neural mechanisms. Over the past several decades, altered EEG oscillations have been reported in AUD [see 20]. EEG alpha power is increased during passive states, and its resting rhythm is associated with a number of functional mechanisms including alertness [21], sustained attention [22], cognitive control [23], and hedonic sensation [24]. Specifically, AUD has been associated with decreased power in resting alpha oscillations, primarily at parietal and/or occipital regions [25–27], which may indicate attentional deficits and altered memory retrieval processing [28].

Attention-deficit/hyperactivity disorder (ADHD) is highly comorbid with AUD [29] and shares common neurobiological anomalies [30], including those in frontal-striatal connectivity [31–33] and alpha power [34]. Methylphenidate (MPH), a dopamine and norepinephrine reuptake inhibitor that increases catecholamine signaling [35], is commonly prescribed to treat ADHD. Although concerns persist regarding MPH misuse in substance use disorders (SUD) [36], it has also been suggested that MPH could be incorporated into treatment of SUD [37]. Behaviorally, MPH reduces impulsivity in healthy adults and adults with ADHD [38,39]. Although null effects of MPH on self-reported craving [40] and cocaine use [41] were reported among adults with cocaine use disorder, it has been shown to reduce self-reported methamphetamine craving in adults with methamphetamine dependence [42], lower cocaine use in cocaine use disorder treatment seekers with comorbid ADHD [43], and enhance inhibitory control in cocaine treatment seekers [44]. Neurobiologically, MPH modulates both task-based and resting-state FC. Rosenberg et al. [45] found enhanced attentional network connectivity by a single dose of MPH in healthy individuals, while Evers and colleagues [46] observed reduced bilateral ventral striatum (VS) responses to feedback in a gambling task among healthy adults. Moreover, an early study demonstrated that MPH resulted in reduced connectivity of NAcc with multiple regions such as ACC, PCC, medial/superior frontal gyrus, middle temporal gyrus, and precuneus [47]. Further, task-based data indicate that the MPH-related improvement in sustained attention is associated with shifts in alpha oscillations among healthy adults [48]. However, resting-state EEG and magnetoencephalography literature have mixed findings on MPH effects, as some found reduced alpha power [49–51], some revealed increased alpha [52,53] or opposite directions of changes across regions [54], while others observed null effects [55,56]. The majority of resting-state EEG studies included children or adolescent samples, and thus MPH effects on resting-state alpha in young adults remain unclear.

Despite reported brain changes associated with MPH in samples with ADHD or SUD, it is uncertain whether this medication has the potential to alleviate AUD symptoms. Therefore, we aimed to determine the influences of an acute dose of MPH on alcohol craving and its neurobiological correlates (i.e., resting-state striatal FC and alpha power). We selected VS as our ROI because of its density of dopamine transporters and the importance of dopaminergic mechanisms in both AUD craving [57] and MPH effectiveness [58]. We recruited young adults with comorbid AUD and ADHD in a resting-state simultaneous fMRI-EEG paradigm to explore the neural mechanisms of MPH. We hypothesized that MPH would decrease alcohol craving, and this effect would be explained by the VS FC and alpha power.

## Methods

### Participants

Fifty-seven adults aged 18-24 years with comorbid AUD and ADHD were recruited via flyers and social media from the local community in Gainesville, Florida. To ensure safety and minimize neurophysiological and self-reported response variations, individuals were excluded if they had cardiac abnormalities, liver disease, psychotic disorders, seizure disorder, neurological disorders, SUD (except for cannabis use disorder because of its high comorbidity in AUD), contraindications for MRI or MPH, current psychoactive medication use (self-report), positive urinalysis (except for THC; see Procedure below), or current pregnancy. The Mini International Neuropsychiatric Interview for DSM-5 for ADHD studies (excluding modules B, L, and M, to reduce participant burden) [59] was conducted by a study clinician (LDF) or a trained researcher (AE) to assess AUD and ADHD symptoms. Only those meeting criteria for both AUD and ADHD were included in this study. The final sample consisted of 33 individuals, all of whom provided written informed consent before participation.

### Procedure

This study was approved by the Institutional Review Board at the University of Florida and registered at ClinicalTrials.gov on December 2, 2023 (ID: NCT06063200; https://clinicaltrials.gov/study/NCT06063200). A randomized, double-blinded, placebo-controlled, within-subjects, counterbalanced experiment was adopted to examine the effects of MPH. A randomization with blocks of four was performed by the pharmacy at the authors’ university. Participants were invited to two in-person sessions spaced at least a week apart, in which the protocols were identical except for the pills they received (i.e., 20-mg MPH or placebo; Supplementary Figure 1).

The protocol began with a urine drug test (benzodiazepines, cocaine, opiates, methamphetamine, amphetamine, and THC), alcohol breath and pregnancy tests, as well as heart rate (≤ 90 BPM) and blood pressure (< 140/90) screening. A brief assessment and interview were administered for individuals with positive THC results (MPH session *n*=1, placebo *n*=3) to ensure they were not acutely intoxicated.

Eligible participants completed baseline (T0) self-report ratings of mood and craving, followed by pill consumption and additional questionnaires. Approximately 60 minutes after pill consumption, they completed the second mood and craving ratings (T1). Next, they participated in a 60-minute neuroimaging session including structural MRI, a resting-state fMRI-EEG scan, and a fMRI-EEG pictorial alcohol cue task, which fell within the high plasma MPH time window [60]. Following the scan, participants completed an Attention Network Test [61] and an Alcohol Attentional Blink Task [62], which took about 30 minutes. At the end of the study session, approximately 2.5 hours after pill intake, participants completed the third set of mood and craving ratings (T2).

### Alcohol Craving and Recent Alcohol Use

The Alcohol Craving Questionnaire-Short Form-Revised (ACQ-SF-R) [63] was derived from the original 47-item ACQ that assesses four dimensions of alcohol craving (compulsivity, expectancy, purposefulness, and emotionality) using 12 items on a scale from one (strongly disagree) to seven (strongly agree). The total sum score was calculated for each timepoint (T0, T1, and T2) and each study visit. Additionally, due to individual differences in AUD severity and drinking patterns in our sample, participants’ past 30-day total number of drinks, estimated from an Alcohol Timeline Followback instrument [64], was a covariate in the statistical analyses.

### FMRI and EEG Acquisition

A high-resolution structural magnetization-prepared rapid gradient-echo (MPRAGE) T1-weighted image was acquired on a 3T Siemens Prisma scanner equipped with a 64-channel head/neck coil (Siemens Healthineers, Erlangen, Germany; TR=2300 ms, TE=2.32 ms, flip angle=8°, voxel size=0.9 × 0.9 × 0.9 mm, 192 sagittal slices, and FoV=240 mm). We collected resting-state fMRI data as 303 BOLD images, using a single-shot gradient-echo EPI pulse sequence (TR=1600 ms, TE=25 ms, FA=40°; 54 axial slices, FoV=230 mm, multi-band acceleration factor=2, GRAPPA acceleration factor=2, and voxel size=2 × 2 × 2 mm with a 0.5 mm inter-slice gap). The fMRI acquisition was preceded by 10 dummy gradient RF pulses to achieve steady-state tissue magnetization.

Concurrently, scalp EEG was acquired using MR-compatible amplifiers and an elastic cap with 64 sintered Ag/AgCl electrodes (BrainAmp and BrainCap MR, Brain Vision, Morrisville, NC) according to the 10-20 International System (ground channel: AFz, reference channel: FCz, sampling rate: 5000 Hz, filter: 250 Hz low-pass). Impedance was kept below 10 KΩ with the application of Abralyt HiCl gel. During the resting-state paradigm, participants were instructed to passively view a white fixation cross on a gray background presented with PsychoPy (v2023.2.2) [65] and “let their minds wander” without focusing on particular thoughts.

### FMRI Data Preprocessing

FMRI data were preprocessed with Analysis of Functional Neuroimages (AFNI, v20.3.00) [66]: detection and interpolation for signal outliers (*3dDespike*); slice-timing correction (*3dTshift*); co-registration of T1 to fMRI images (*align_epi_anat.py*); normalizing T1 to a Montreal Neurological Institute template (MNI_avg152T1; *@auto_tlrc*); motion correction and alignment (*3dvolreg* and *3dAllineate*); extraction of time-series nuisance variables including 24 motion parameters [67] based on *3dvolreg* outputs and the first five aCompCor components of both white matter and cerebrospinal fluid (FMRIB’s Automated Segmentation Tool and AFNI’s *3dmaskSVD*); data smoothing with a 6-mm Gaussian kernel (*3dmerge*). A general linear modeling approach was used to regress out the nuisance signals (motion parameters and aCompCor components) using *3dDeconvolve* and *3dTproject* with the polynomial parameter set to automatic. Timepoints with a framewise displacement>0.25 mm along with the preceding and following timepoints were interpolated with -cenmode set to NTRP to allow accurate band-pass filtering (0.01 to 0.1 Hz, *3dBandpass*) but were censored in FC analysis.

Bilateral VS timeseries were extracted from preprocessed but unsmoothed volumes at MNI coordinates −13, 8, −13 and 16, 7, −12 as the average signal within 5-mm spheres (*3dmaskave*) [68].

### Seed-Based Whole-Brain VS FC

We calculated the whole-brain VS FC using *3dfim+* (with aforementioned motion censoring) and converted values to Fisher Z scores. To ignore irrelevant signals and reduce the number of voxel-wise tests, a binary gray matter mask estimated by FMRIB’s Automated Segmentation Tool was applied (probability threshold≥5%). To prevent the statistical models from being ill-conditioned, FC values were multiplied by 1000 before statistical analysis.

VS FC was computed for MPH and placebo sessions, and their contrast (MPH-placebo) was created using *3dLME* with random intercepts, while including covariates (age, sex, and pill order). We used *3DFWHMx* with the acf option to assess the smoothness in the residuals generated by *3dTproject*, and the cluster threshold was determined using *3dClustSim* with NN2, uncorrected voxel-wise *p*-value≤0.005, cluster alpha=0.05, and bi-sided options, yielding a cluster size threshold of 160 voxels.

### EEG Data Preprocessing

MRI gradient artifacts were removed from EEG data using the adaptive Optimal Basis Set (aOBS) method via MATLAB-based FMRIB plugin for EEGLAB with unused ECG being excluded during the estimation [69]. The EEG data were then preprocessed via MNE-Python v1.11.0 (Python 3.13.9) [70] with the following steps: 1) downsampling to 250 Hz and dropping ECG channel (*.resample* and *.drop_channels*); 2) detection and repair of bridging channels potentially caused by excess gel (*.compute_bridged_electrodes* and *.interpolate_bridged_electrodes*) [71]; 3) re-referencing to the whole-brain mean activity (*.set_eeg_reference*); 4) ICA computation (infomax) with raw data band-pass filtered with 1-100 Hz (*.filter*), identification of muscle, eye, heartbeat, and line noise components by ICLabel and removal from the non-filtered data [72,73]; 5) band-pass filtering (1-45 Hz); 6) segmentation into 4,800-ms, non-overlapping epochs (*.Epochs*); 7) further artifact removal with Autoreject (*AutoReject()* and *.fit*), a cross-validation and robust evaluation metric approach estimating the optimal peak-to-peak threshold [74].

### EEG Alpha Power

The mean alpha power calculation (8-12 Hz) used the multitaper method with DC correction (*.compute_psd*) [75]. The EEG power unit was converted to the scale of µV^2^, then log-transformed, resulting in the unit of decibel (dB) before statistical analysis. We calculated the mean power at frontal (Fz, F1, F2, F3, F4, F5, and F6), frontal-central (FC1, FC2, FC3, FC4, FC5, and FC6), central (Cz, C1, C2, C3, C4, C5, and C6), central-parietal (CPz, CP1, CP2, CP3, CP4, CP5, and CP6), parietal (Pz, P1, P2, P3, P4, P5, and P6), parietal-occipital (POz, PO3, and PO4), and occipital regions (Oz, O1, and O2).

### Statistical Analyses

#### MPH Effects

All statistical analyses were implemented using R 4.5.2 (significance level set at *p≤*0.05) [76]. We examined the effect of pill on ACQ scores and alpha power across both sessions. We used linear mixed-effects models (*lmer*, *lme4* package) to examine the main effect of pill while including covariates (sex, age, visit number, pill order, and past 30-day total number of drinks). For the craving model, the dependent variable was the ACQ scores collected at T1 and T2, and we examined the effect of timepoint and pill, while specifying T0 ACQ scores as an additional covariate. Additionally, we examined the MPH effect on alpha power of each region in independent models with FDR correction (*p.adjust*, *stats* package).

#### Mediation analyses

Within-person analyses examine how individuals change from their own means, which is more causally informative for detecting treatment mechanisms than between-person analysis [77]. Hence, we computed within-person mediation models to determine whether VS FC explain the pill effect on T2 craving using *lavaan* with 5000 bootstrapping iterations [78]. Prior to the analysis, we person-mean-centered the ACQ score (across two visits and three timepoints) and VS FC (across two visits). In both frontal-striatal and parietal-striatal mediation models, we included T0 craving and past 30-day drinks as covariates given their significant effects in the craving linear mixed-effects model.

## Results

### Demographic and Psychometric data

The sample included 33 participants; see Table 1 for demographic characteristics. Three participants’ EEG data in the MPH session were excluded from EEG analyses due to missing data (*n*=1) or having more than four bridging channels which may lead to inaccurate interpolation (*n*=2).

**Figure 1.**
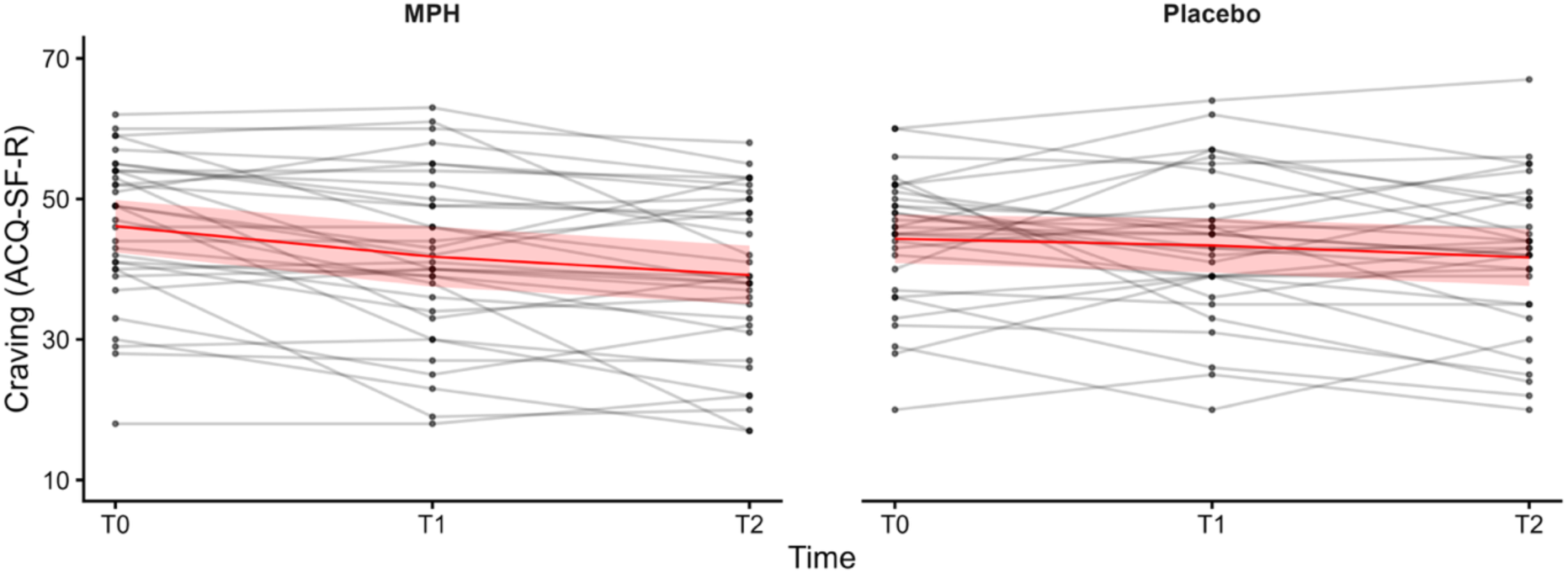
Self-reported craving across time by pill type. ACQ-SF-R: Alcohol Craving Questionnaire-Short Form-Revised

**Table 1.** Demographic data.

|  | Count (%) | Range | Mean (SD) |
|---|---|---|---|
| **Sex** |  |  |  |
| Male | 16 (48%) |  |  |
| Female | 17 (52%) |  |  |
| **Age** |  | 18-24 | 20.91 (1.86) |
| **Race** |  |  |  |
| White | 23 (70%) |  |  |
| Black | 4 (12%) |  |  |
| Asian | 3 (9%) |  |  |
| More than one race | 3 (9%) |  |  |
| **AUD symptom** |  | 2-11 | 5.55 (2.55) |
| **ADHD type** |  |  |  |
| Inattentive | 5 (15%) |  |  |
| Hyperactive-impulsive | 1 (3%) |  |  |
| Combined | 27 (82) |  |  |
| **Pill order** |  |  |  |
| MPH-Placebo | 17 (52%) |  |  |
| Placebo-MPH | 16 (48%) |  |  |
| **Completion** |  |  |  |
| MPH | 33 (100%) |  |  |
| Placebo | 31 (94%) |  |  |
| **Past 30-day drinks** |  | 3-146 | 34.7 (29.50) |

### MPH Effect on Craving

The linear model with T1 and T2 craving as the dependent variables and adjusting for T0 baseline craving showed significantly decreased craving on MPH compared to placebo (β=-3.81, *p=*0.001). Furthermore, there was a significant time effect (β=-2.29, *p=*0.04), manifested by the decreased craving at T2 versus T1. Detailed statistical results are shown in Supplementary Table 1.

### MPH Effect on VS Functional Connectivity

The seed-based FC and EEG alpha power results are shown in Figure 2. During the MPH session, there was a significant positive correlation between VS and a frontal-subcortical cluster covering bilateral inferior frontal gyrus, insula, putamen, and amygdala, while there were negative correlations of VS with the left superior frontal gyrus and supplementary motor area.

**Figure 2.**
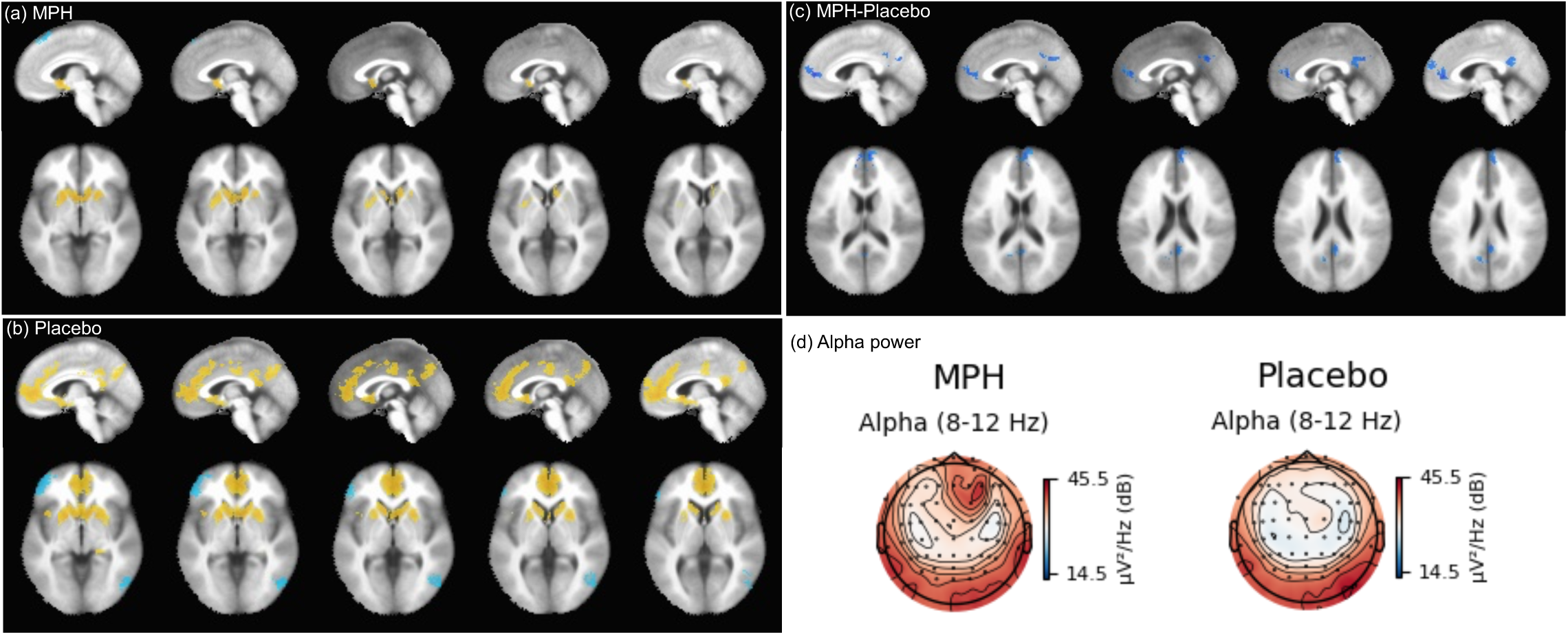
Seed-based whole-brain VS FC (thresholds: voxel-wise p-value≤.005, cluster alpha≤.05) in (a) MPH session, (b) placebo session, (c) MPH-placebo contrast, and (d) topographic maps of EEG alpha power in MPH and placebo sessions.

In the placebo session, participants had a similar positive VS FC pattern with an extension to the dorsal portion of the ACC, superior medial frontal gyrus, middle cingulate cortex, precuneus, and PCC. Additionally, VS was negatively correlated with the middle orbital gyrus as well as inferior and superior occipital gyri.

The FC contrast demonstrated that relative to placebo, MPH decreased the connectivity of VS with a frontal cluster (542 voxels, peak at MNI −8, 62, 8) covering bilateral ACC and bilateral superior medial frontal gyrus along with a parietal cluster (248 voxels, peak at MNI 0, −62, 30) covering bilateral precuneus and PCC.

### MPH Effect on EEG Alpha Power

Among seven models analyzing the drug effect on alpha power, none of them demonstrated a significant effect of MPH (*p*s*>*0.05), despite trends of increased alpha power at frontal and parietal regions by MPH. Detailed statistical results are shown in Supplementary Table 1.

### Mediations by VS Functional Connectivity

The MPH effect on T2 craving was mediated by VS FC. Although the paths between drug and craving were not significant when including the mediators (β=-0.33 to 0.28, *p*s*>*0.05), we found significant paths between MPH and frontal-striatal FC (β=-88.72, *p<*0.001) and between frontal-striatal FC and craving (β=0.04, *p=*0.02, Figure 3a). Furthermore, the model showed significant total (β=-3.12, *p=*0.04) and indirect effects (β=-3.40, *p=*0.02). Similarly, there were significant paths between MPH and parietal-striatal FC (β=-86.26, *p<*0.001) and from parietal-striatal FC to craving (β=0.03, *p=*0.03), along with significant total (β=-3.12, *p=*0.04) and indirect effects (β=-2.79, *p=*0.03; Figure 3b), suggesting significant variances explained by both frontal-striatal and parietal-striatal connectivity.

**Figure 3.**
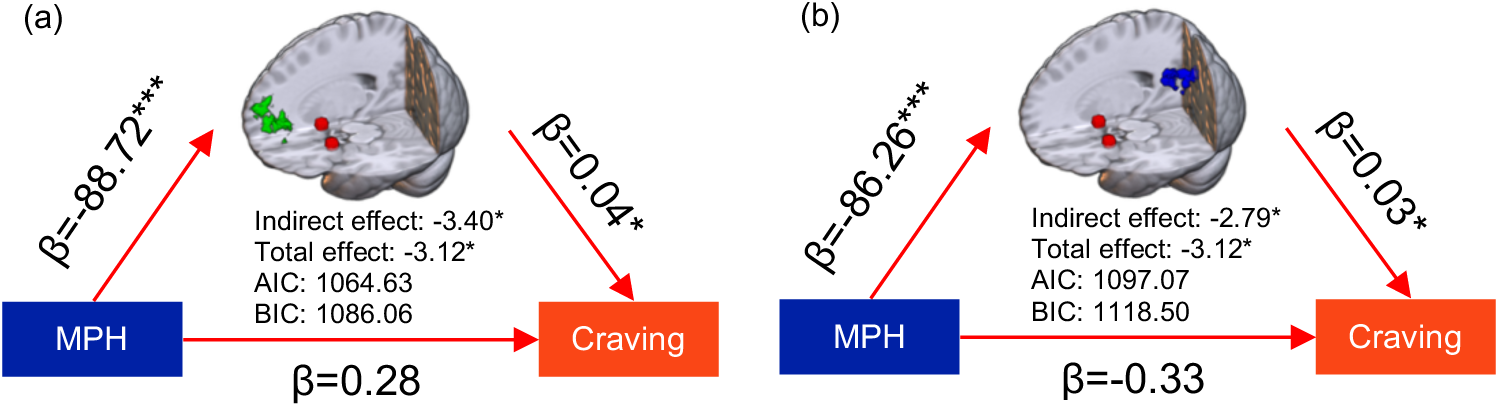
Mediating effects of (a) frontal-striatal FC and (b) parietal-striatal FC. \**p*<.05, \*\*\**p* <.001.

As there were positive associations between these VS connections across drug conditions (MPH: *r=*0.47, *p*=.03; placebo: *r=*0.49, *p*=.02), we used an exploratory dual mediation model to examine whether the mediating effects were separate, unique, or primarily driven by one of the connections (Supplementary Figure 2). The dual mediation model revealed non-significant individual indirect effects (*p*s>0.05) despite a significant total effect (β=-3.11, *p=*0.04) and total indirect effect (β=-3.51, *p=*0.02), as well as a non-significant difference in indirect effects between frontal-striatal and parietal-striatal FC (*p=*0.91). This finding suggests that the two connections shared variance and likely contribute overlapping effects on craving, rather than exerting independent influences.

## Discussion

The present study demonstrated that acute administration of MPH reduced self-reported alcohol craving in young adults with comorbid AUD and ADHD. This result conforms with other reported effects of MPH in SUDs, such as reduced risk of relapse [79] and decreased methamphetamine craving [42], extending its reported effects to craving for alcohol. Moreover, the current study design enabled us to demonstrate that changes in striatal connectivity serve as potential mechanisms underlying MPH-induced craving reductions.

With a predefined ROI pertaining to reward processing, we found that MPH weakened the connectivity of bilateral VS with ACC and medial prefrontal regions that underlie cognitive control and/or self-regulation in addictive behaviors [80–82]. Particularly, a neuromodulation study in patients with AUD suggested that targeting ACC and medial prefrontal cortex with repetitive transcranial magnetic stimulation reduces craving and binge drinking, alongside reduced resting-state FC between the ACC and striatum [83]. The observed alteration in FC parallels MPH-induced decreases in NAcc FC with frontal regions including medial frontal gyrus and ACC in healthy adults [47]. On the other hand, a study in cocaine use disorder showed that MPH increased FC of NAcc with medial orbitofrontal cortex [84], perhaps reflecting a change in reward/valuation circuitry distinct from the ACC-NAcc connection identified in the current study.

The present study also detected an MPH-induced reduction in VS FC with a posterior cluster that consisted of bilateral precuneus and PCC, two major nodes within the default mode network that underlies internal attention orientation, episodic memory retrieval, and self-related information processing [85–87]. The precuneus is also consistently engaged in alcohol cue reactivity in AUD [88]. Elevated PCC reactivity to alcohol images was observed in AUD patients compared to controls [89], and increased precuneus activity during alcohol-taste cue exposure was associated with greater AUD severity as well as nonsignificant positive associations with craving [90]. The identified effect of MPH on parietal-striatal FC may reflect a correction of an AUD-associated deficit, as NAcc-PCC connectivity is stronger in binge drinkers compared with low drinkers [91], and reduced striatal-precuneus FC has been associate with better AUD treatment outcomes (e.g., dropped out and relapse rates) [15]. Altogether, the significant mediating effects of reduced cortical-subcortical FC suggest MPH may reduce craving through a normalization of AUD-associated circuitry [10].

The EEG analyses revealed that alpha oscillations were not significantly affected by MPH, despite a trend of alpha power elevation at frontal and parietal regions. Although the evidence for altered alpha power is inconclusive [20], some studies have reported attenuated resting-state alpha power in AUD [27,93–95] and ADHD [96]. The literature also suggests that increased alpha power is related to abstinence from substance use. Martínez-Maldonado et al. [97] demonstrated that compared to healthy controls and AUD individuals with long-term abstinence (six to 13 months), short-term abstainers (< six months) had the least alpha power, whereas there was no significant difference between controls and long-term abstainers. Similarly, a recent cocaine use disorder study identified increased alpha power in adults who were currently abstinent compared to their non-abstinent counterparts [98]. Alpha power reflects arousal state and is associated with correlates of addiction such as impulsivity [99], sustained attention [100], and cognitive control [96]. The present patterns of unchanged alpha power align with some of the null effects of MPH in children and adults with ADHD [55,56], implying that MPH may not regulate this biomarker of sustained attention and addictive behaviors in comorbid AUD and ADHD. Nonetheless, one cannot preclude the possibility that the small sample size led to an underpowered EEG analysis to detect changes.

The current study represents a proof-of-concept that normalizing cognitive- and reward-related neural circuits in AUD, particularly in individuals with deficits in these domains (i.e., ADHD), could improve craving specifically, and thus has the potential to improve AUD-related outcomes. Due to its psychostimulant properties, MPH has been examined as a potential therapeutic for stimulant use disorders (i.e., methamphetamine and cocaine use disorders) [42–44]. Although preliminary data suggested MPH may reduce craving in stimulant use disorder [42], the limited efficacy has been proposed to stem from neural adaptations related to chronic use of stimulants that could not be recovered by MPH [101]. In the current study, we recruited young adults without stimulant use disorders, and with pre-existing cognitive and reward-related neural differences (ADHD), which may be more amenable to MPH treatment. The results suggest that potential therapeutic effects of MPH in addiction are not specific to stimulant use disorders but may act through more general addiction-associated circuits. Nonetheless, MPH as a treatment in AUD and SUD has been the topic of debate due to concerns of potential misuse [36]. Other non-stimulant or non-pharmacological treatment approaches that similarly target the identified craving-related brain circuits should also be explored. Additionally, future studies will be needed to determine how the identified brain changes may relate to actual alcohol use and AUD symptoms in a treatment setting.

### Limitations

This proof-of-concept pilot study only recruited individuals with comorbid AUD and ADHD. Future work will be required to determine whether similar MPH effects would be observed in individuals without comorbid ADHD or in social drinkers. Additionally, although sex was balanced across groups and adjusted in statistical models, the modest sample size precluded testing sex differences. Given data indicating that females may experience a greater MPH-induced dopamine release in VS than males [102], subsequent studies should be powered for such analyses.

## Conclusion

The current study sheds light on the potential mechanisms by which MPH attenuates alcohol craving in young adults with ADHD and AUD. Using a double-blinded, randomized, and placebo-controlled experiment, we examined how MPH alters whole-brain FC of bilateral VS and alpha power at rest. Both reduced frontal-striatal and parietal-striatal FC explained the craving reduction produced by MPH. Notably, these MPH effects potentially reflect a normalization of these measures, as AUD and ADHD have been characterized by VS hyperconnectivity. By revealing the connectivity mechanisms underlying the effects of MPH on alcohol craving, our preliminary evidence has the potential to inform the development of tailored treatment for AUD in clinical settings.

## Data Availability Statement

The data that support the findings of the present study are available from the corresponding author upon reasonable request.

## Acknowledgement

A portion of this work was performed at the National High Magnetic Field Laboratory’s Advanced Magnetic Resonance Imaging and Spectroscopy (AMRIS) Facility at the Evelyn F. and William L. McKnight Brain Institute at the University of Florida, which is supported by National Science Foundation Cooperative Agreement DMR-2128556 and the State of Florida.

## Author contributions

CCY: conceptualization, methodology, validation, formal analysis, investigation, writing (original draft, review & editing), visualization, project administration. JA: investigation, writing (review & editing), project administration. LDDP: investigation, writing (review & editing), project administration. LDF: investigation, writing (review & editing), supervision, project administration. SJN: resources, writing (review & editing), supervision. AE: conceptualization, methodology, validation, investigation, data curation, writing (review & editing), supervision, project administration, funding acquisition.

## Funding

This research was supported by Professional Development Funds and the Accelerator Program awarded by the Evelyn F. and William L. McKnight Brain Institute at the University of Florida.

## Notes

### Competing Interest Statement

The authors have declared no competing interest.

### Clinical Trial

NCT06063200

### Author Declarations

This study was approved by the Institutional Review Board at the University of Florida.

### Summary of Updates

We update the manuscript title.

## References

1. Compton WM, Einstein EB, Han B. 12-month Prevalence Estimates of Substance Use Disorders Using DSM-5 Versus DSM-IV Criteria Among U.S. Nonelderly Adults With Substance Use. Am J Psychiatry. 2024;181:1018–1021.

2. Jun S, Park H, Kim U-J, Choi EJ, Lee HA, Park B, et al. Cancer risk based on alcohol consumption levels: a comprehensive systematic review and meta-analysis. Epidemiol Health. 2023;45:e2023092.

3. Isaacs JY, Smith MM, Sherry SB, Seno M, Moore ML, Stewart SH. Alcohol use and death by suicide: A meta-analysis of 33 studies. Suicide Life Threat Behav. 2022;52:600–614.

4. Wang G, Li DY, Vance DE, Li W. Alcohol Use Disorder as a Risk Factor for Cognitive Impairment. J Alzheimers Dis. 2023;94:899–907.

5. American Psychiatric Association. Diagnostic and statistical manual of mental disorders: DSM-5. 5th ed. Washington, D.C: American Psychiatric Association; 2013.

6. Galandra C, Basso G, Cappa S, Canessa N. The alcoholic brain: neural bases of impaired reward-based decision-making in alcohol use disorders. Neurol Sci. 2018;39:423–435.

7. Lees B, Mewton L, Stapinski LA, Squeglia LM, Rae CD, Teesson M. Neurobiological and Cognitive Profile of Young Binge Drinkers: a Systematic Review and Meta-Analysis. Neuropsychol Rev. 2019;29:357–385.

8. Canario E, Chen D, Biswal B. A review of resting-state fMRI and its use to examine psychiatric disorders. Psychoradiology. 2021;1:42–53.

9. Smitha K, Akhil Raja K, Arun K, Rajesh P, Thomas B, Kapilamoorthy T, et al. Resting state fMRI: A review on methods in resting state connectivity analysis and resting state networks. Neuroradiol J. 2017;30:305–317.

10. Arienzo D, Happer JP, Molnar SM, Alderson-Myers A, Marinkovic K. Binge drinking is associated with altered resting state functional connectivity of reward-salience and top down control networks. Brain Imaging Behav. 2020;14:1731–1746.

11. Bottino M, Bocková N, Poller NW, Smolka MN, Böhmer J, Walter H, et al. Relating Functional Connectivity and Alcohol Use Disorder: A Systematic Review and Derivation of Relevance Maps for Regions and Connections. Hum Brain Mapp. 2025;46:e70156.

12. Elsayed M, Syan SK, Belisario KL, MacKillop E, Amlung M, Sweet LH, et al. Resting-State Functional Connectivity and Alcohol Use Disorder: A Case-Control Study. J Neuropsychiatry Clin Neurosci. 2026;38:179–187.

13. Gerchen MF, Rentsch A, Kirsch M, Kiefer F, Kirsch P. Shifts in the functional topography of frontal cortex-striatum connectivity in alcohol use disorder. Addict Biol. 2019;24:1245–1253.

14. Kamarajan C, Ardekani BA, Pandey AK, Kinreich S, Pandey G, Chorlian DB, et al. Differentiating Individuals with and without Alcohol Use Disorder Using Resting-State fMRI Functional Connectivity of Reward Network, Neuropsychological Performance, and Impulsivity Measures. Behav Sci. 2022;12:128.

15. Kohno M, Dennis LE, McCready H, Hoffman WF. Executive Control and Striatal Resting-State Network Interact with Risk Factors to Influence Treatment Outcomes in Alcohol-Use Disorder. Front Psychiatry. 2017;8:182.

16. Morales AM, Stark NA, Nagel BJ. Ventral striatal resting-state functional connectivity in adolescents is associated with earlier onset of binge drinking. Drug Alcohol Depend. 2021;227:109010.

17. Song H, Yang P, Zhang X, Tao R, Zuo L, Liu W, et al. Atypical effective connectivity from the frontal cortex to striatum in alcohol use disorder. Transl Psychiatry. 2024;14:381.

18. Soleimani G, Joutsa J, Moussawi K, Siddiqi SH, Kuplicki R, Bikson M, et al. Converging Evidence for Frontopolar Cortex as a Target for Neuromodulation in Addiction Treatment. Am J Psychiatry. 2024;181:100–114.

19. Tanabe J, Hickman J, Tekriwal A, Sakai J, Abosch A, Ojemann S, et al. Electrophysiology and Functional Magnetic Resonance Imaging of Cue Craving: Potential Biomarkers for Therapeutic Neuromodulation in Addiction. Biol Psychiatry Glob Open Sci. 2026;6:100622.

20. Liu Y, Chen Y, Fraga-González G, Szpak V, Laverman J, Wiers RW, et al. Resting-state EEG, Substance use and Abstinence After Chronic use: A Systematic Review. Clin EEG Neurosci. 2022;53:344–366.

21. Sadaghiani S, Scheeringa R, Lehongre K, Morillon B, Giraud A-L, Kleinschmidt A. Intrinsic Connectivity Networks, Alpha Oscillations, and Tonic Alertness: A Simultaneous Electroencephalography/Functional Magnetic Resonance Imaging Study. J Neurosci. 2010;30:10243–10250.

22. Campbell AJ, Anijärv TE, Pace T, Treacy C, Lagopoulos J, Hermens DF, et al. Resting-state EEG correlates of sustained attention in healthy ageing: Cross-sectional findings from the LEISURE study. Neurobiol Aging. 2024;144:68–77.

23. Mahjoory K, Cesnaite E, Hohlefeld FU, Villringer A, Nikulin VV. Power and temporal dynamics of alpha oscillations at rest differentiate cognitive performance involving sustained and phasic cognitive control. NeuroImage. 2019;188:135–144.

24. Van Bochove ME, Ketel E, Wischnewski M, Wegman J, Aarts E, De Jonge B, et al. Posterior resting state EEG asymmetries are associated with hedonic valuation of food. Int J Psychophysiol. 2016;110:40–46.

25. Ehlers CL, Phillips E. Association of EEG alpha variants and alpha power with alcohol dependence in Mexican American young adults. Alcohol. 2007;41:13–20.

26. Saletu-Zyhlarz GM. DIFFERENCES IN BRAIN FUNCTION BETWEEN RELAPSING AND ABSTAINING ALCOHOL-DEPENDENT PATIENTS, EVALUATED BY EEG MAPPING. Alcohol Alcohol. 2004;39:233–240.

27. Tcheslavski GV, Gonen FF. Alcoholism-related alterations in spectrum, coherence, and phase synchrony of topical electroencephalogram. Comput Biol Med. 2012;42:394–401.

28. Mumtaz W, Vuong PL, Malik AS, Rashid RBA. A review on EEG-based methods for screening and diagnosing alcohol use disorder. Cogn Neurodyn. 2018;12:141–156.

29. Rohner H, Gaspar N, Philipsen A, Schulze M. Prevalence of Attention Deficit Hyperactivity Disorder (ADHD) among Substance Use Disorder (SUD) Populations: Meta-Analysis. Int J Environ Res Public Health. 2023;20:1275.

30. Luderer M, Ramos Quiroga JA, Faraone SV, Zhang-James Y, Reif A. Alcohol use disorders and ADHD. Neurosci Biobehav Rev. 2021;128:648–660.

31. Castellanos FX, Proal E. Large-scale brain systems in ADHD: beyond the prefrontal–striatal model. Trends Cogn Sci. 2012;16:17–26.

32. Oldehinkel M, Beckmann CF, Pruim RHR, Van Oort ESB, Franke B, Hartman CA, et al. Attention-Deficit/Hyperactivity Disorder Symptoms Coincide With Altered Striatal Connectivity. Biol Psychiatry Cogn Neurosci Neuroimaging. 2016;1:353–363.

33. Posner J, Park C, Wang Z. Connecting the Dots: A Review of Resting Connectivity MRI Studies in Attention-Deficit/Hyperactivity Disorder. Neuropsychol Rev. 2014;24:3–15.

34. Slater J, Joober R, Koborsy BL, Mitchell S, Sahlas E, Palmer C. Can electroencephalography (EEG) identify ADHD subtypes? A systematic review. Neurosci Biobehav Rev. 2022;139:104752.

35. Jaeschke RR, Sujkowska E, Sowa-Kućma M. Methylphenidate for attention-deficit/hyperactivity disorder in adults: a narrative review. Psychopharmacology (Berl). 2021;238:2667–2691.

36. Chiappini S, Gramuglia PD, Mosca A, Cavallotto C, Miuli A, Corkery JM, et al. Methylphenidate abuse and misuse in patients affected with a psychiatric disorder and a substance use disorder: a systematic review. Front Psychiatry. 2024;15:1508732.

37. Van Ruitenbeek P, Franzen L, Mason NL, Stiers P, Ramaekers JG. Methylphenidate as a treatment option for substance use disorder: a transdiagnostic perspective. Front Psychiatry. 2023;14:1208120.

38. Aron AR, Dowson JH, Sahakian BJ, Robbins TW. Methylphenidate improves response inhibition in adults with attention-deficit/hyperactivity disorder. Biol Psychiatry. 2003;54:1465–1468.

39. Daood M, Peled-Avron L, Ben-Hayun R, Nevat M, Aharon-Peretz J, Tomer R, et al. Fronto-striatal connectivity patterns account for the impact of methylphenidate on choice impulsivity among healthy adults. Neuropharmacology. 2022;216:109190.

40. Konova AB, Moeller SJ, Tomasi D, Volkow ND, Goldstein RZ. Effects of Methylphenidate on Resting-State Functional Connectivity of the Mesocorticolimbic Dopamine Pathways in Cocaine Addiction. JAMA Psychiatry. 2013;70:857.

41. Schubiner H, Downey KK, Arfken CL, Johanson C-E, Schuster CR, Lockhart N, et al. Double-blind placebo-controlled trial of methylphenidate in the treatment of adult ADHD patients with comorbid cocaine dependence. Exp Clin Psychopharmacol. 2002;10:286–294.

42. Rezaei F, Emami M, Zahed S, Morabbi M-J, Farahzadi M, Akhondzadeh S. Sustained-release methylphenidate in methamphetamine dependence treatment: a double-blind and placebo-controlled trial. DARU J Pharm Sci. 2015;23:2.

43. Levin FR, Evans SM, Brooks DJ, Garawi F. Treatment of cocaine dependent treatment seekers with adult ADHD: Double-blind comparison of methylphenidate and placebo. Drug Alcohol Depend. 2007;87:20–29.

44. Li CR, Morgan PT, Matuskey D, Abdelghany O, Luo X, Chang JLK, et al. Biological markers of the effects of intravenous methylphenidate on improving inhibitory control in cocaine-dependent patients. Proc Natl Acad Sci. 2010;107:14455–14459.

45. Rosenberg MD, Zhang S, Hsu W-T, Scheinost D, Finn ES, Shen X, et al. Methylphenidate Modulates Functional Network Connectivity to Enhance Attention. J Neurosci. 2016;36:9547–9557.

46. Evers EA, Stiers P, Ramaekers JG. High reward expectancy during methylphenidate depresses the dopaminergic response to gain and loss. Soc Cogn Affect Neurosci. 2017;12:311–318.

47. Ramaekers JG, Evers EA, Theunissen EL, Kuypers KPC, Goulas A, Stiers P. Methylphenidate reduces functional connectivity of nucleus accumbens in brain reward circuit. Psychopharmacology (Berl). 2013;229:219–226.

48. Dockree PM, Barnes JJ, Matthews N, Dean AJ, Abe R, Nandam LS, et al. The Effects of Methylphenidate on the Neural Signatures of Sustained Attention. Biol Psychiatry. 2017;82:687–694.

49. Clarke AR, Barry RJ, McCarthy R, Selikowitz M. EEG differences between good and poor responders to methylphenidate and dexamphetamine in children with attention-deficit/hyperactivity disorder. Clin Neurophysiol. 2002;113:194–205.

50. Loo SK, Bilder RM, Cho AL, Sturm A, Cowen J, Walshaw P, et al. Effects of d-Methylphenidate, Guanfacine, and Their Combination on Electroencephalogram Resting State Spectral Power in Attention-Deficit/Hyperactivity Disorder. J Am Acad Child Adolesc Psychiatry. 2016;55:674–682.e1.

51. Wienbruch C, Paul I, Bauer S, Kivelitz H. The influence of methylphenidate on the power spectrum of ADHD children – an MEG study. BMC Psychiatry. 2005;5:29.

52. Craggs MD, Wright JJ, Werry JS. A pilot study of the effects of methylphenidate on the vigilance-related EEG in hyperactivity. Electroencephalogr Clin Neurophysiol. 1980;48:34–42.

53. Loo SK, Hopfer C, Teale PD, Reite ML. EEG Correlates of Methylphenidate Response in ADHD: Association With Cognitive and Behavioral Measures: J Clin Neurophysiol. 2004;21:457–464.

54. Hermens DF, Williams LM, Clarke S, Kohn M, Cooper N, Gordon E. Responses to methylphenidate in adolescent AD/HD: Evidence from concurrently recorded autonomic (EDA) and central (EEG and ERP) measures. Int J Psychophysiol. 2005;58:21–33.

55. Janssen TWP, Bink M, Geladé K, Van Mourik R, Maras A, Oosterlaan J. A randomized controlled trial into the effects of neurofeedback, methylphenidate, and physical activity on EEG power spectra in children with ADHD. J Child Psychol Psychiatry. 2016;57:633–644.

56. Skirrow C, McLoughlin G, Banaschewski T, Brandeis D, Kuntsi J, Asherson P. Normalisation of frontal theta activity following methylphenidate treatment in adult attention-deficit/hyperactivity disorder. Eur Neuropsychopharmacol. 2015;25:85–94.

57. Koob GF, Vendruscolo L. Theoretical Frameworks and Mechanistic Aspects of Alcohol Addiction: Alcohol Addiction as a Reward Deficit/Stress Surfeit Disorder. In: Sommer WH, Spanagel R, editors. Behav. Neurosci. Alcohol Addict. Basic Mech. Anim. Stud., Cham: Springer Nature Switzerland; 2025. p. 17–77.

58. Senior D, Ahmed R, Arnavut E, Carvalho A, Lee WX, Blum K, et al. Behavioral, Neurochemical and Developmental Effects of Chronic Oral Methylphenidate: A Review. J Pers Med. 2023;13:574.

59. Sheehan DV, Lecrubier Y, Sheehan KH, Amorim P, Janavs J, Weiller E, et al. The Mini-International Neuropsychiatric Interview (M.I.N.I.): The Development and Validation of a Structured Diagnostic Psychiatric Interview for DSM-IV and ICD-10. J Clin Psychiatry. 1998;59:22–33.

60. Kimko HC, Cross JT, Abernethy DR. Pharmacokinetics and Clinical Effectiveness of Methylphenidate: Clin Pharmacokinet. 1999;37:457–470.

61. Fan J, McCandliss BD, Sommer T, Raz A, Posner MI. Testing the Efficiency and Independence of Attentional Networks. J Cogn Neurosci. 2002;14:340–347.

62. Elton A, Faulkner ML, Robinson DL, Boettiger CA. Acute depletion of dopamine precursors in the human brain: effects on functional connectivity and alcohol attentional bias. Neuropsychopharmacology. 2021;46:1421–1431.

63. Singleton EG, Tiffany S, Henningfield JE. Alcohol Craving Questionnaire (ACQ-NOW): background, scoring, and administration. 1994.

64. Sobell LC, Agrawal S, Sobell MB, Leo GI, Young LJ, Cunningham JA, et al. Comparison of a quick drinking screen with the timeline followback for individuals with alcohol problems. J Stud Alcohol. 2003;64:858–861.

65. Peirce J, Gray JR, Simpson S, MacAskill M, Höchenberger R, Sogo H, et al. PsychoPy2: Experiments in behavior made easy. Behav Res Methods. 2019;51:195–203.

66. Cox RW. AFNI: Software for Analysis and Visualization of Functional Magnetic Resonance Neuroimages. Comput Biomed Res. 1996;29:162–173.

67. Friston KJ, Williams S, Howard R, Frackowiak RSJ, Turner R. Movement-Related effects in fMRI time-series. Magn Reson Med. 1996;35:346–355.

68. Carruzzo F, Kaiser S, Tobler PN, Kirschner M, Simon JJ. Increased ventral striatal functional connectivity in patients with schizophrenia during reward anticipation. NeuroImage Clin. 2022;33:102944.

69. Niazy RK, Beckmann CF, Iannetti GD, Brady JM, Smith SM. Removal of FMRI environment artifacts from EEG data using optimal basis sets. NeuroImage. 2005;28:720–737.

70. Gramfort A, Luessi M, Larson E, Engemann DA, Strohmeier D, Brodbeck C, et al. MEG and EEG data analysis with MNE-Python. Front Neurosci. 2013;7.

71. Tenke CE, Kayser J. A convenient method for detecting electrolyte bridges in multichannel electroencephalogram and event-related potential recordings. Clin Neurophysiol. 2001;112:545–550.

72. Li A, Feitelberg J, Saini AP, Höchenberger R, Scheltienne M. MNE-ICALabel: Automatically annotating ICA componentswith ICLabel in Python. J Open Source Softw. 2022;7:4484.

73. Pion-Tonachini L, Kreutz-Delgado K, Makeig S. ICLabel: An automated electroencephalographic independent component classifier, dataset, and website. NeuroImage. 2019;198:181–197.

74. Jas M, Engemann DA, Bekhti Y, Raimondo F, Gramfort A. Autoreject: Automated artifact rejection for MEG and EEG data. NeuroImage. 2017;159:417–429.

75. Slepian D. Prolate Spheroidal Wave Functions, Fourier Analysis, and Uncertainty-V: The Discrete Case. Bell Syst Tech J. 1978;57:1371–1430.

76. R Core Team. R: A Language and Environment for Statistical Computing. Vienna, Austria: R Foundation for Statistical Computing; 2025.

77. Curran PJ, Bauer DJ. The Disaggregation of Within-Person and Between-Person Effects in Longitudinal Models of Change. Annu Rev Psychol. 2011;62:583–619.

78. Rosseel Y. **lavaan** : An *R* Package for Structural Equation Modeling. J Stat Softw. 2012;48.

79. Konstenius M, Jayaram-Lindström N, Guterstam J, Beck O, Philips B, Franck J. Methylphenidate for attention deficit hyperactivity disorder and drug relapse in criminal offenders with substance dependence: a 24-week randomized placebo-controlled trial. Addiction. 2014;109:440–449.

80. Goldstein RZ, Woicik PA, Maloney T, Tomasi D, Alia-Klein N, Shan J, et al. Oral methylphenidate normalizes cingulate activity in cocaine addiction during a salient cognitive task. Proc Natl Acad Sci. 2010;107:16667–16672.

81. Hartwell KJ, Johnson KA, Li X, Myrick H, LeMatty T, George MS, et al. Neural correlates of craving and resisting craving for tobacco in nicotine dependent smokers. Addict Biol. 2011;16:654–666.

82. Zhao Y, Sallie SN, Cui H, Zeng N, Du J, Yuan T, et al. Anterior Cingulate Cortex in Addiction: New Insights for Neuromodulation. Neuromodulation Technol Neural Interface. 2021;24:187–196.

83. Harel M, Perini I, Kämpe R, Alyagon U, Shalev H, Besser I, et al. Repetitive Transcranial Magnetic Stimulation in Alcohol Dependence: A Randomized, Double-Blind, Sham-Controlled Proof-of-Concept Trial Targeting the Medial Prefrontal and Anterior Cingulate Cortices. Biol Psychiatry. 2022;91:1061–1069.

84. Konova AB, Moeller SJ, Tomasi D, Volkow ND, Goldstein RZ. Effects of Methylphenidate on Resting-State Functional Connectivity of the Mesocorticolimbic Dopamine Pathways in Cocaine Addiction. JAMA Psychiatry. 2013;70:857.

85. Cavanna AE, Trimble MR. The precuneus: a review of its functional anatomy and behavioural correlates. Brain. 2006;129:564–583.

86. Leech R, Sharp DJ. The role of the posterior cingulate cortex in cognition and disease. Brain. 2014;137:12–32.

87. Leech R, Braga R, Sharp DJ. Echoes of the Brain within the Posterior Cingulate Cortex. J Neurosci. 2012;32:215–222.

88. Zeng J, Yu S, Cao H, Su Y, Dong Z, Yang X. Neurobiological correlates of cue-reactivity in alcohol-use disorders: A voxel-wise meta-analysis of fMRI studies. Neurosci Biobehav Rev. 2021;128:294–310.

89. Fukushima S, Kuga H, Oribe N, Mutou T, Yuzuriha T, Ozawa H, et al. Behavioural cue reactivity to alcohol-related and non-alcohol-related stimuli among individuals with alcohol use disorder: An fMRI study with a visual task. PLOS ONE. 2020;15:e0229187.

90. Courtney KE, Ghahremani DG, London ED, Ray LA. The association between cue-reactivity in the precuneus and level of dependence on nicotine and alcohol. Drug Alcohol Depend. 2014;141:21–26.

91. Suárez-Suárez S, Cadaveira F, Barrós-Loscertales A, Pérez-García JM, Holguín SR, Blanco-Ramos J, et al. Influence of binge drinking on the resting state functional connectivity of university Students: A follow-up study. Addict Behav Rep. 2025;21:100585.

92. Kohno M, Dennis LE, McCready H, Hoffman WF. Executive Control and Striatal Resting-State Network Interact with Risk Factors to Influence Treatment Outcomes in Alcohol-Use Disorder. Front Psychiatry. 2017;8:182.

93. Jones FW, Holmes DS. Alcoholism, alpha production, and biofeedback. J Consult Clin Psychol. 1976;44:224–228.

94. Kumar S, Ghosh S, Tetarway S, Sinha RK. Support vector machine and fuzzy C-mean clustering-based comparative evaluation of changes in motor cortex electroencephalogram under chronic alcoholism. Med Biol Eng Comput. 2015;53:609–622.

95. Mumtaz W, Vuong PL, Xia L, Malik AS, Rashid RBA. Automatic diagnosis of alcohol use disorder using EEG features. Knowl-Based Syst. 2016;105:48–59.

96. Deiber M-P, Hasler R, Colin J, Dayer A, Aubry J-M, Baggio S, et al. Linking alpha oscillations, attention and inhibitory control in adult ADHD with EEG neurofeedback. NeuroImage Clin. 2020;25:102145.

97. Martínez-Maldonado A, Rubio G, Sion A, Jurado-Barba R. Brain oscillatory functioning after long-term alcohol abstinence. Int J Psychophysiol. 2022;177:240–248.

98. Webber HE, Kessler DA, Schmitz JM, Lane SD, Suchting R. The Effects of Abstinence status and Sleep Quality on Resting State Alpha Power in Cocaine Use Disorder. Clin EEG Neurosci. 2026;57:341–350.

99. Hüpen P, Kumar H, Shymanskaya A, Swaminathan R, Habel U. Impulsivity Classification Using EEG Power and Explainable Machine Learning. Int J Neural Syst. 2023;33:2350006.

100. Coelli S, Barbieri R, Reni G, Zucca C, Bianchi AM. EEG indices correlate with sustained attention performance in patients affected by diffuse axonal injury. Med Biol Eng Comput. 2018;56:991–1001.

101. Dürsteler K, Berger E-M, Strasser H, Caflisch C, Mutschler J, Herdener M, et al. Clinical potential of methylphenidate in the treatment of cocaine addiction: a review of the current evidence. Subst Abuse Rehabil. 2015:61.

102. Manza P, Shokri-Kojori E, Wiers CE, Kroll D, Feldman D, McPherson K, et al. Sex differences in methylphenidate-induced dopamine increases in ventral striatum. Mol Psychiatry. 2022;27:939–946.

