## Supplementary tables/figures for "Methylphenidate Effects on Resting-State fMRI-EEG and Alcohol Craving in Comorbid Alcohol Use and Attention-Deficit/Hyperactivity Disorders: A Randomized Controlled Experiment"

### Supplementary materials

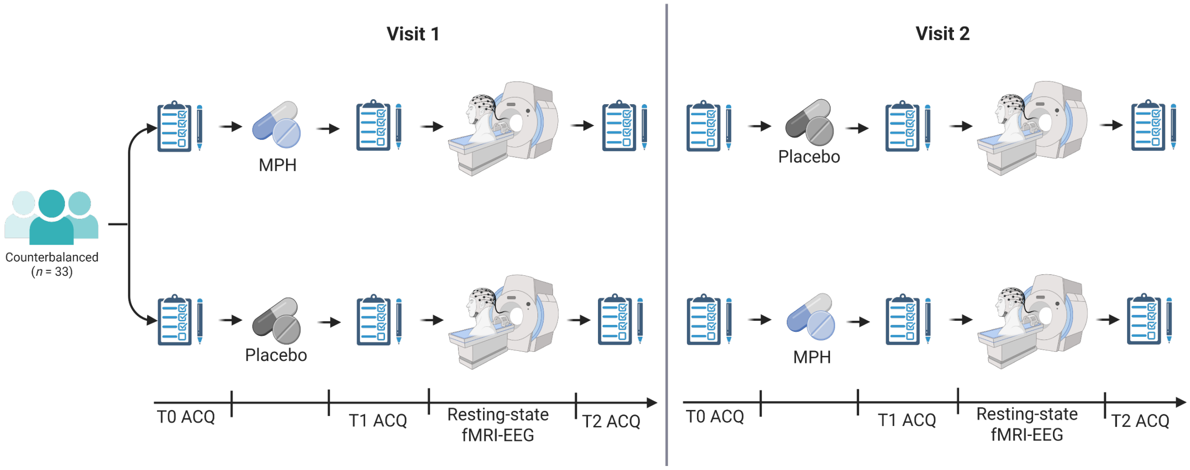



*Supplementary Figure 1. Study procedure diagram. ACQ: Alcohol Craving Questionnaire-Short Form-Revised, MPH: methylphenidate.*

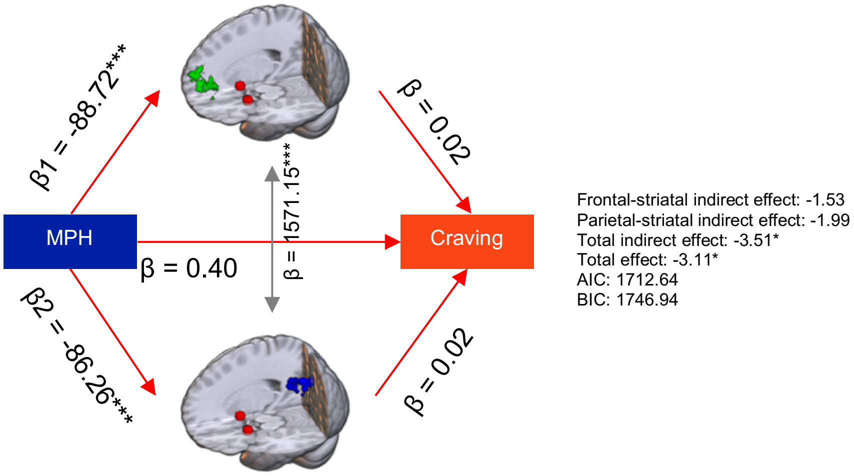


*Supplementary Figure 2. Dual mediation model by frontal-striatal (top) and parietal-striatal (bottom) FC when T0 craving and drinks in the past 30 day were controlled. *$p < .05$, ***$p < .001$*

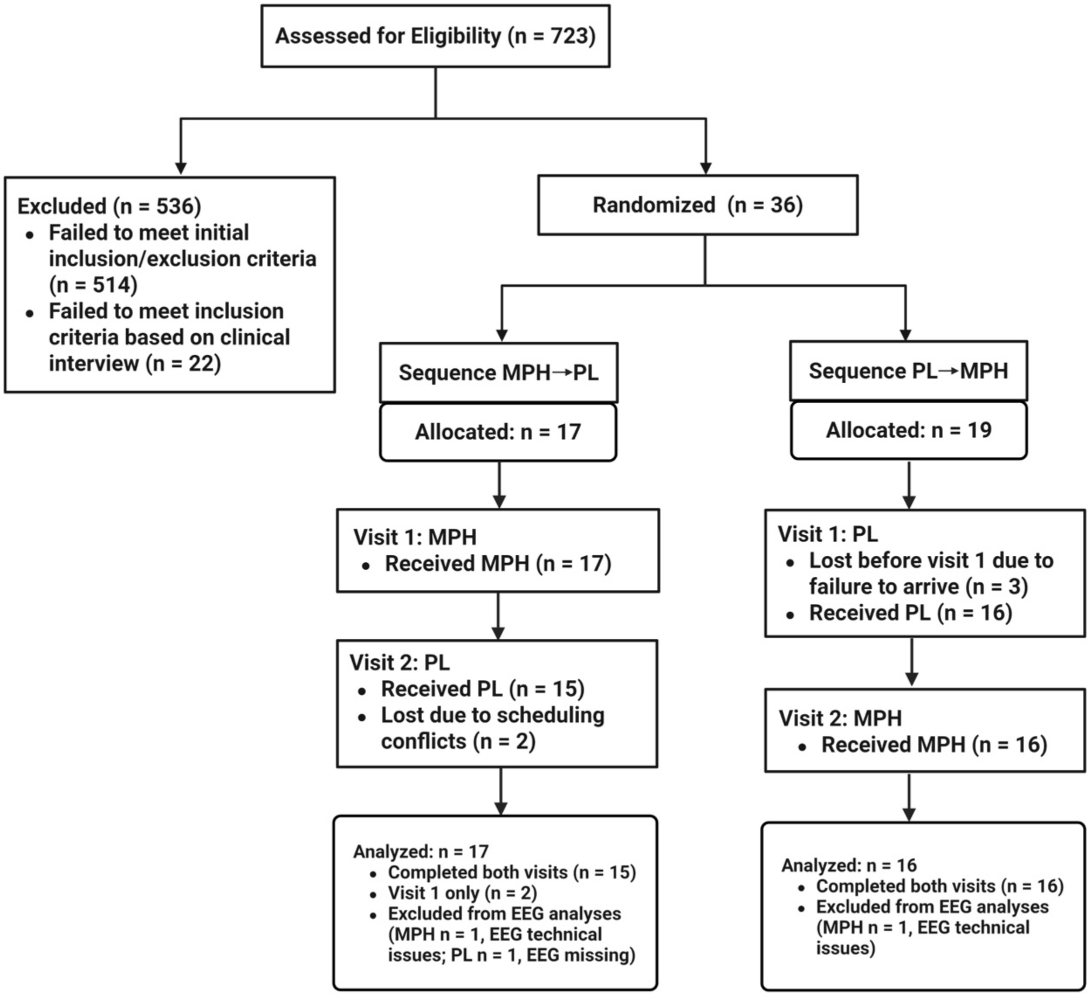



*Supplementary Figure 3. CONSORT flowchart*

*Supplementary Table 1. Between-person MPH effects on craving score and EEG alpha power*

| | **Dependent variables** | | | | | | | |
|---|---|---|---|---|---|---|---|---|
| | Craving (ACQ-SF-R) | EEG alpha power | | | | | | |
| | | Frontal | Frontal-central | Central | Central-parietal | Parietal | Parietal-occipital | Occipital |
| Intercept | 25.19 (12.35) | 31.02 (6.61)*** | 33.18 (6.26***) | 32.38 (5.86)*** | 32.08 (6.12)*** | 30.80 (6.64)*** | 29.90 (7.68)*** | 37.92 (9.08)*** |
| Pill | -3.81 (1.12)** | .18 (1.06) | .57 (1.01) | .65 (.94) | 1.05 (.99) | 1.07 (.87) | .80 (.96) | -.13 (.95) |
| ACQ time | -2.29 (1.08)* | | | | | | | |
| T0 craving | .63 (.09)*** | | | | | | | |
| Visit | -1.24 (1.11) | -.46 (1.06) | -.05 (1.01) | -.02 (.94) | -.09 (.99) | -.59 (.87) | -.45 (.96) | -.32 (.94) |
| Order | -2.03 (1.95) | -.60 (1.10) | -1.10 (1.04) | -.79 (.97) | -.50 (1.01) | -.19 (1.10) | -.10 (1.27) | .25 (1.50) |
| Sex | -1.73 (2.04) | -2.09 (1.19) | -2.35 (1.13)* | -1.80 (1.06) | -1.30 (1.10) | 1.03 (1.18) | -1.57 (1.37) | -1.99 (1.60) |
| Age | -.38 (.55) | -.03 (.30) | -.15 (.29) | -.16 (.27) | -.19 (.28) | -.07 (.31) | .07 (.35) | -.13 (.42) |
| 30-day drinking | .10 (.03)*** | -.001 (.02) | -.02 (.02) | -.03 (.02) | -.02 (.02) | -.01 (.02) | .01 (.03) | .02 (.03) |

ACQ-SF-R: Alcohol Craving Questionnaire-Short Form-Revised. The dependent variable in the craving model consisted of T1 and T2 ACQ scores. Presented values are model estimates and SD based on uncentered ACQ and EEG alpha power values. *$p \leq .05$, **$p \leq .01$, ***$p \leq .001$.
